# Defining intradialytic hypotension: a comparison of four definitions across 107,974 sessions, enabled by on-premise language-model structuring of nursing records

**DOI:** 10.64898/2026.12.01.26369350

**Authors:** Kosaku Iwatsubo, Shouichi Fujimoto

**Author notes:** **Correspondence:** Kosaku Iwatsubo, MD, PhD. Oshirokata Kidney Clinic, 5743-2 Oshirokata-Tsunehisa, Miyazaki, Miyazaki 880-0916, Japan.

## Abstract

**Background:** Guideline definitions of intradialytic hypotension (IDH) require symptoms, but large studies define IDH by blood pressure (BP) alone, because symptoms and interventions are documented mainly in free-text nursing records. We validated an on-premise large language model (LLM) pipeline that structures these records, and we compared four IDH definitions in the same sessions.

**Methods:** We studied all maintenance dialysis sessions at one Japanese clinic (107,974 sessions, 244 patients; July 2018–October 2026). Two open-weight LLMs, run on a single desktop computer, classified 43,843 candidate nursing records for documented symptoms and interventions; a record was positive when both models were positive. A physician blinded to the model output scored 200 records not used for development (reference standard). The definitions were nadir (systolic BP <90 mmHg), fall (systolic BP fall ≥30 mmHg), intervention, and symptomatic IDH (nadir or fall, with a documented symptom or an intervention). Mortality was examined in an exploratory landmark analysis.

**Results:** Both models processed all records without errors, in about one week. Against the reference standard, the pipeline reached kappa values of 0.78 for symptoms and 0.86 for interventions (sensitivity 87% and 91%, specificity 95% and 96%). This agreement was far higher than that of simple keyword matching (kappa 0.13 and 0.59), but lower than the agreement between two physicians (0.94 and 0.95). The four definitions gave very different frequencies: nadir 5.5%, fall 40.0%, intervention 8.2% and symptomatic IDH 7.1%. The two BP-only definitions agreed only slightly with each other (kappa 0.09), so they identified largely different sessions. Nearly half of the interventions (47%) were documented only in the nursing text; with machine data alone, symptomatic IDH was identified in 3.3% of sessions instead of 7.1%. The frequency of symptomatic IDH changed little in all sensitivity analyses (6.3–7.9%). In the landmark analysis (203 patients, 73 deaths), symptomatic IDH was associated with mortality (hazard ratio per 10 percentage points 1.58, 95% confidence interval 1.28–1.96); the association remained after adjustment for the nadir definition and clinical covariates (1.62, 1.26–2.09).

**Conclusions:** A dialysis clinic can structure its own nursing records with open-weight LLMs on a single desktop computer, with no patient data leaving the facility. This makes a symptomatic definition of IDH measurable in routine data. Symptomatic IDH identified different sessions from the BP-only definitions, was stable, and was associated with mortality in an exploratory analysis.

## INTRODUCTION

Intradialytic hypotension (IDH) is one of the most common complications of maintenance haemodialysis. It is associated with mortality, cardiovascular events, vascular access thrombosis and inadequate solute removal [1–3]. There is, however, no consensus definition. The Kidney Disease Outcomes Quality Initiative (K/DOQI) guideline defines IDH as a fall in blood pressure (BP) together with symptoms, and the European Best Practice Guidelines (EBPG) define it as a fall in BP together with clinical symptoms and the need for a nursing intervention [4, 5]. Other guideline bodies and research groups have used further definitions, which combine BP criteria, symptoms and interventions in different ways [6]. A recent consensus conference suggested that BP and volume management should be reassessed after any symptomatic fall in systolic BP (SBP), or when the nadir SBP is below 90 mmHg [1]. In large datasets, however, definitions are usually based on measured BP alone. Reported frequencies vary several-fold depending on the definition [7]. The association with mortality also depends on the definition: in a large United States cohort, a nadir SBP below 90 mmHg was most strongly associated with death [8].

The symptoms required by the guideline definitions are typically documented as free text in nursing records. Interventions are only partly captured by machine data; the rest exist only in the text. Reading these records manually is impractical at the scale of modern dialysis datasets, which contain hundreds of thousands of sessions. Large-scale research has therefore relied on definitions based on BP values alone, and the use of symptom-based definitions in retrospective studies has been hindered by the lack of symptom data in large databases [6].

Language models can now read free text at this scale, but their use in dialysis records has not been validated in full. Classical natural language processing can extract symptoms from dialysis records better than administrative codes [9], but it requires engineering specific to each task. Large language models (LLMs) have greatly reduced this engineering burden. In the dialysis field, early reports include feasibility work on public clinical corpora [10] and two conference abstracts: a small single-centre validation with a sensitivity of 71% [11], and a large industrial pipeline that used a cloud-hosted proprietary model [12].

Many dialysis facilities are free-standing clinics without an informatics department, whereas the reported pipelines come from large organizations or depend on cloud services. What is still missing is a validation of the complete process from real-world nursing records to analysable event variables, judged against a blinded physician reference standard in the same way as a diagnostic test. Such a pipeline must also run entirely on site, because at most dialysis facilities patient data cannot leave the premises. Open-weight LLMs, which can be downloaded and run entirely on local hardware, meet both requirements.

This study had two aims. First, we developed a fully on-premise pipeline in which two LLMs convert dialysis nursing records into structured variables. We tested this pipeline in five ways: against a blinded physician reference standard, against a keyword baseline, by categorizing a sample of inter-model disagreements, by an external check against the machine logs, and by a full reading of sessions outside the keyword net. Second, we applied the validated pipeline to 107,974 sessions and measured how four IDH definitions agree with each other and with actual clinical practice. In addition, as an exploratory analysis, we examined the association of each definition with all-cause mortality.

## METHODS

### Study design and setting

We conducted this single-centre retrospective study at an outpatient dialysis facility in Miyazaki, Japan. We included all maintenance dialysis sessions recorded between July 2018, when the dialysis machine management system (DiaCom, Nipro Corporation, Osaka, Japan) was introduced, and October 2026. All processing and analysis ran on a single on-premise desktop computer (Apple Mac Studio, 2022 model; M1 Max, 64 GB memory). No patient data left the facility, no cloud service or external network connection was used, and patient names were never imported into the research database. The completed TRIPOD-LLM checklist [13] is provided as supplementary material.

### Data sources and database construction

We integrated three routinely collected data streams into one research database, with one row per dialysis session (Figure 1): (1) machine logs recorded every 15 seconds (approximately 116 million data points, including delivered ultrafiltration, ultrafiltration interruptions and rapid fluid boluses); (2) automated intradialytic BP measurements (approximately 960,000 readings, typically every 30 minutes); and (3) free-text nursing records (approximately 690,000 entries). We have reported intradialytic BP indices from this facility previously [14, 15].

**Figure 1.**
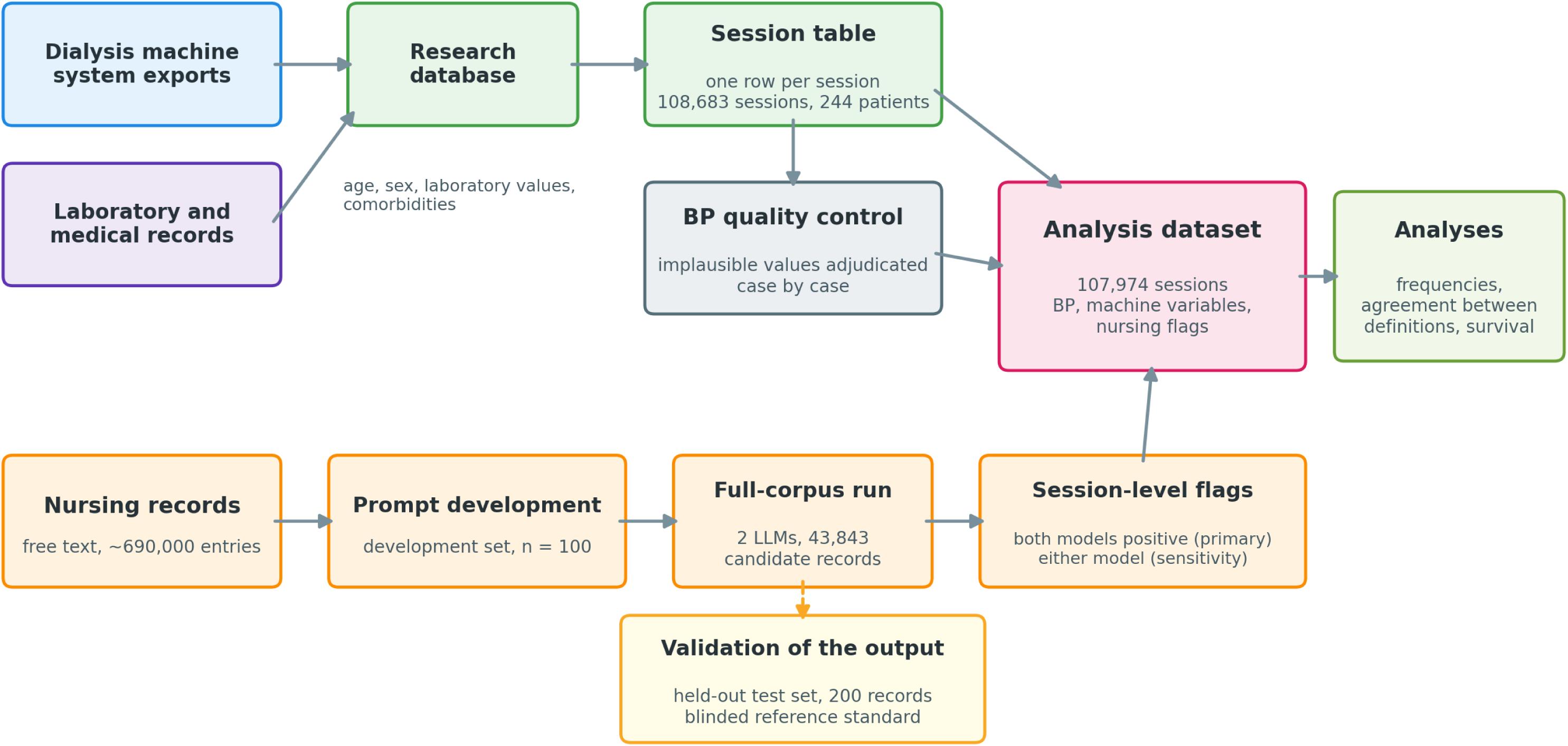
Data flow of the study. Machine logs and BP measurements exported from the dialysis machine management system, laboratory and medical records, and free-text nursing records were integrated into one research database with one row per session. The LLM prompt was developed on a development set; the output of the full run was validated on a held-out test set. Further checks are described in the text. All processing ran on a single on-premise desktop computer, and no patient data left the facility. BP, blood pressure; LLM, large language model.

After removal of test records and the BP quality control described below, the database held 108,683 sessions from 244 patients. The primary analysis set consisted of 107,974 sessions treated with haemodialysis (HD), intermittent infusion haemodiafiltration (I-HDF) or online haemodiafiltration (OL-HDF) (Supplementary Figure S1). We excluded sessions on days with low-density lipoprotein apheresis or β2-microglobulin adsorption, because their haemodynamic profiles differ systematically.

### Blood pressure quality control

The dialysis consoles measured intradialytic BP with integrated automated oscillometric devices. Rarely, when the console could not obtain a reliable reading, staff measured BP with an upper-arm electronic sphygmomanometer (Elemano, Terumo Corporation, Tokyo, Japan) and entered the value manually. In a small number of sessions, BP was measured on the lower limb when upper-arm measurement was not feasible; the measurement site is documented only in the nursing records (186 records in 87 patients). Artifactual readings occur, for example when a patient lies on the cuff arm. We therefore adjudicated every session with a nadir SBP below 50 mmHg (n = 100) against the nursing record and the measurement sequence: 53 were true severe hypotension and were kept, and 47 were measurement errors and were set to missing. In the 50–59 mmHg band, we adjudicated all 34 sessions that had no corroboration in nursing records or machine logs (6 true, 28 errors). Values of 60 mmHg or higher were accepted as measured, because they are clinically plausible and could not be judged from the records. All adjudications were logged.

In addition, a structured screening identified nine patients on clinical grounds: three with pervasive measurement difficulty, five whose BP is chronically low, and one whose measurements were sparse at the patient’s own request. These nine patients stayed in the primary analysis, and we repeated the analyses without them as sensitivity analyses.

### LLM-based structuring of nursing records

A keyword net of 10 terms, covering BP, typical symptoms and typical interventions (Supplementary Text S1), selected candidate records that might describe haemodynamic events; 43,843 records entered LLM processing. We ran two open-weight LLMs from different developers (gpt-oss:20b, OpenAI [16]; gemma3:27b, Google [17]) locally via the Ollama runtime (version 0.40.5), with temperature 0 and output constrained to a fixed structured format (JavaScript Object Notation, JSON). Both were 4-bit quantized builds (20.9 and 27.0 billion parameters), and gpt-oss was run with its reasoning effort set to low. A fixed prompt instructed each model to extract three items per record: a documented BP fall, hypotension-related symptoms and acute interventions. Negated symptoms, such as “no nausea”, were recorded in a separate output field. The models were instructed to extract only what is documented in the text. Records judged positive by both models formed the primary variables (the both-model flags). Records judged positive by either model were kept for sensitivity analyses. The IDH definitions were applied afterwards, by combining the both-model flags with measured BP and machine data, so the definitions can change without re-running the models.

We developed the prompt in two stages. We wrote an initial prompt on a small sample of records and applied it to a development set of 100 further records, which a physician had scored blind to the model output. We examined the errors on this development set and revised the prompt once. This final prompt was used for the full run and was not changed afterwards.

Both models completed all 43,843 records without processing errors, in unattended batches over about one week. All reported metrics refer to the stored output of this run. Per-item inter-model agreement was 92–94% on the full corpus. The full extraction prompt and the scoring codebook (English translations) are provided as supplementary material (Supplementary Texts S1 and S2).

### Reference standard, validation and reliability

One nephrologist (K.I., the first rater) developed the prompt and the codebook and created the reference standard. The codebook is a written, versioned document that defines every scoring rule in terms of what is documented in the nursing record. A second physician (the second rater) independently scored the 100 development-set records, blinded to the first rater’s scores and to the model output. Disagreements, and items the first rater had marked as pending, were resolved by consensus and written into the codebook as explicit rules. The first rater also re-scored 30 records after more than two weeks to check the rules (Supplementary Text S3). Each rule change was logged with its reason.

Supplementary Table S1 lists the record sets used for development and validation. We validated the pipeline in five steps. The first three steps concerned the model output for individual records. First, we evaluated the output of the full run in the same way as a diagnostic test. After the run, we drew 200 records at random from the candidate records of sessions that had not been used at any stage of prompt or codebook development (held-out test set). The first rater, blinded to the model output, scored these records under the final codebook to form the reference standard. The reference standard was fixed before the model output was unblinded, and the stored model judgements were then compared against this reference standard. Second, to measure what the LLM adds over simple keyword matching, we applied the candidate-selection keywords themselves as classifiers to the same 200 records. Third, we adjudicated a sample of 122 records on which the two models disagreed, and categorized the reasons for disagreement (Supplementary Table S2).

The last two steps looked for events that the keyword net might have missed. Fourth, we used the machine logs. In 542 sessions, the machine logs recorded an intervention (a rapid fluid bolus, or an ultrafiltration interruption of ≥15 minutes) although the keyword net had selected no record. Both models processed every nursing record of these sessions (2,238 records), and the first rater reviewed the sessions in which both models judged a symptom or an intervention to be documented. Fifth, the first rater read the complete nursing records of sessions outside the keyword net. This review targeted sessions in which a documented event could have been missed: sessions that met the BP criterion (definition A or B, given below) but did not meet definition D, and in which the keyword net had selected no nursing record. There were 29,217 such sessions, and we drew 300 of them at random. Symptoms and interventions were scored for each session under the same codebook; where the timing of an event was unclear, the time stamp of the record was checked. To keep the reading attentive, 30 randomly drawn definition-D-positive sessions were mixed in, and the first rater did not know which sessions they were.

For inter-rater reliability, the second rater independently scored the 200 records of the held-out test set under the final codebook, blinded to the first rater’s scores and to the model output. The two raters’ scores were not changed after comparison. The second rater’s scores were used only to measure inter-rater reliability; the reference standard consisted of the first rater’s scores.

### Definitions of intradialytic hypotension

We applied four operational definitions to each session. Each definition has a letter and a short name, which are used together throughout:

Definition A (nadir): nadir SBP <90 mmHg [8, 18].

Definition B (fall): a fall in SBP of ≥30 mmHg from the first intradialytic measurement [7, 8, 19].

Definition C (intervention): a documented acute intervention in the nursing record (both models positive), a machine-recorded rapid fluid bolus, or a machine-recorded ultrafiltration interruption of ≥15 minutes.

Definition D (symptomatic IDH): the BP criterion (A or B) together with the symptom criterion (S) or the intervention criterion (C); that is, D = (A or B) and (S or C) (Figure 2).

**Figure 2.**
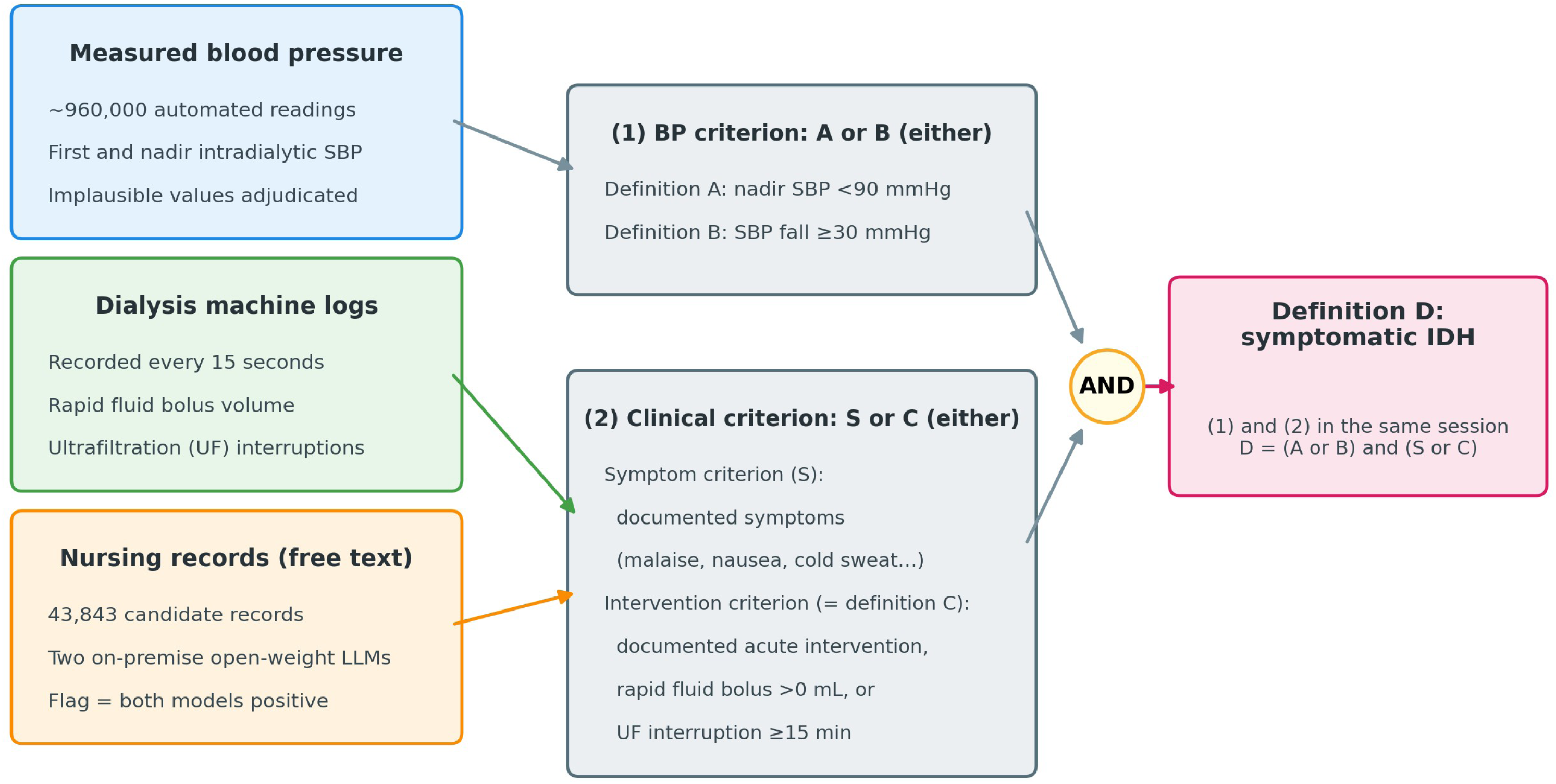
Ascertainment of definition D (symptomatic IDH). Measured BP supplies the BP criterion (definition A or B). LLM-structured nursing records supply the symptom criterion (S) and documented interventions (both models positive). Machine logs supply rapid fluid boluses and ultrafiltration interruptions of ≥15 minutes. Documented and machine-recorded interventions together form the intervention criterion, which is definition C. Definition D requires the BP criterion together with the clinical criterion (S or C): D = (A or B) and (S or C). BP, blood pressure; IDH, intradialytic hypotension; LLM, large language model; SBP, systolic blood pressure; UF, ultrafiltration.

The symptom criterion (S) is met when hypotension-related symptoms are documented in the nursing record (both models positive). S contains no BP requirement, so it is a criterion and not an IDH definition. Definition D is specific to this study. It is a multicomponent definition of a common kind: a BP criterion combined with a clinical criterion [6]. The clinical criterion is met by documented symptoms or by an intervention; one of the two is enough. We did not require both because symptoms are incompletely documented in routine records.

We examined four variants of definition D as sensitivity analyses. The stricter form requires both a symptom and an intervention: (A or B) and S and C. D-union is the same as D, except that documented symptoms and interventions are counted when either model is positive. D-objective is (A or B) together with a machine-recorded intervention, with no nursing-record input; it shows how much of definition D depends on the nursing record. In the fourth variant, a documented BP fall was accepted as an alternative to the measured BP criterion; the documented BP fall is otherwise not part of definitions A to D, because the BP criterion was taken from the measured values. We also varied the thresholds across clinically plausible ranges: nadir 80–100 mmHg, fall 20–40 mmHg, interruption 5–30 minutes (Supplementary Table S3).

Definition C is part of definition D. Agreement between C and D is therefore high by construction. For a fair comparison, we removed the intervention criterion from D, leaving (A or B) and S, and compared this with definition C.

### Statistical analysis

We report the frequency of each definition at the session level, pairwise agreement between definitions (Cohen’s kappa), and overlap (cross-tabulations). Sensitivity and specificity are reported with Wilson 95% confidence intervals (CI). We stratified frequencies by treatment modality. To characterize the symptom criterion (S), we grouped the extracted symptom phrases into clinical categories. The session-level analyses are descriptive. Sessions from the same patient are not independent (244 patients contributed 107,974 sessions), so we report no session-level significance tests. The exploratory survival analysis is the only inferential analysis; it operates at the patient level, where each patient contributes one observation.

We used DuckDB (version 1.5.6) and Python (version 3.10.12) for data processing and descriptive analyses. We recalculated the validation and agreement statistics independently in R (version 4.5.2). Every processing and analysis step was implemented as a numbered, saved script, so each reported number can be traced to a specific script.

### Exploratory landmark survival analysis

We examined the association between IDH and all-cause mortality as an exploratory analysis, in a landmark design, following the approach of earlier work on IDH definitions and mortality [8]. For each patient, we measured the IDH rate under each definition during the first 180 days of observation. Patients with at least 20 sessions in this window (about 7 weeks of thrice-weekly treatment) entered the analysis, so that each patient’s IDH rate was based on a sufficient number of sessions. Follow-up for mortality began at the end of the window and continued until death or the end of follow-up in November 2026.

We fitted Cox models adjusted for age and sex. The exposure was the IDH rate under each definition, expressed per 10 percentage points. For display, we also grouped patients by the IDH rate under definition D (<5%, 5% to <15%, and ≥15%). Models with additional covariates (diabetes, cardiovascular disease and serum albumin; then dialysis vintage and haemoglobin) served as sensitivity analyses. Cardiovascular disease was defined as a history of ischaemic heart disease, cerebrovascular disease or peripheral arterial disease before the landmark. Diabetes and cardiovascular disease were ascertained from the electronic medical record. Serum albumin and haemoglobin were the means of the pre-dialysis values during the 180-day window, and dialysis vintage was measured at the landmark. A model containing definitions A and D together examined whether each remained associated with mortality after adjustment for the other. Survival analyses used the survival package (version 3.8.3) in R.

## RESULTS

### Cohort characteristics

The primary analysis set comprised 107,974 sessions from 244 patients (median age 74 years [interquartile range (IQR) 66–82] at first session; 68.9% male). The median observation period was 31 months per patient [IQR 10–55], with a median of 379 sessions per patient [129–677]. I-HDF accounted for 74,951 sessions (69.4%), HD for 29,986 (27.8%) and OL-HDF for 3,037 (2.8%). During observation, two or more modalities were used in 102 patients (41.8%). Table 1 shows the patient and session characteristics.

**Table 1.**
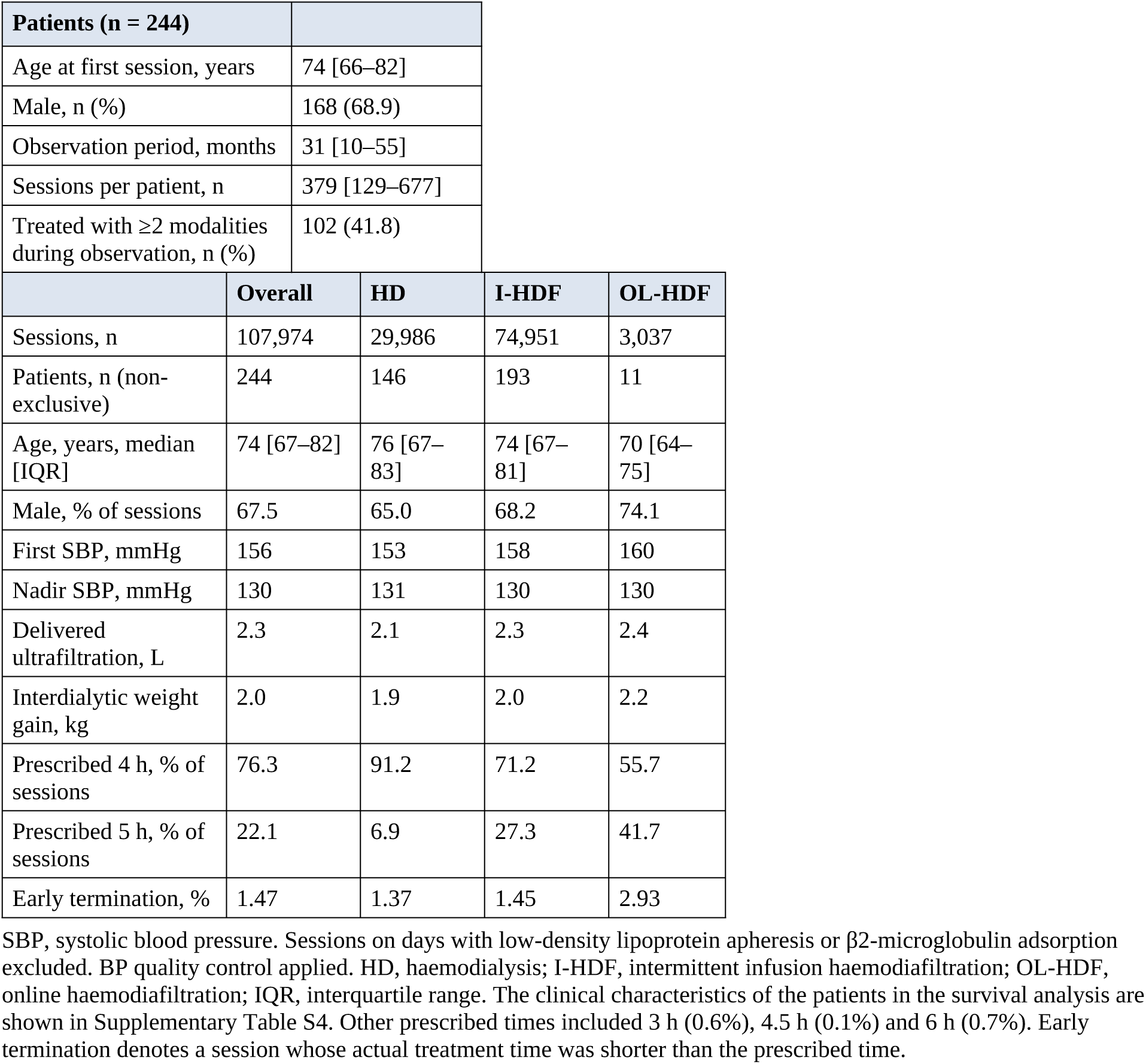
Patient and session characteristics (July 2018 – October 2026). Continuous variables are medians [IQR] or medians.

### LLM structuring and validation

The both-model flags were accurate, but they did not reach the agreement between two physicians (Table 2). Both models processed all 43,843 candidate records without processing errors. The validation used the held-out test set (200 records; documented BP falls in 24, symptoms in 31 and interventions in 55). Each model identified the three items with a sensitivity of 87–100% and a specificity of 88–95% (kappa 0.64– 0.87). The both-model flags had a sensitivity of 100% for documented BP falls, 87% for symptoms and 91% for interventions, with a specificity of 97%, 95% and 96% (kappa 0.87, 0.78 and 0.86). The lowest single-model value was the specificity of gpt-oss for documented BP falls (88%, 21 false positives); requiring both models to be positive reduced the false positives to 6. On the same 200 records, the two physicians agreed with each other at kappa 0.98 for documented BP falls, 0.94 for symptoms and 0.95 for interventions (raw agreement 98.0–99.5%), so the both-model flags did not reach the agreement between physicians. Keyword matching was much weaker. Applied directly as classifiers to the same 200 records, the keyword groups reached kappa 0.42 for BP falls, 0.13 for symptoms and 0.59 for interventions. Keyword matching does not handle negation (“no nausea”) or context (saline used for drip infusions or for catheter flushes and locks; ultrafiltration stopped because the target was reached).

**Table 2.** Validation of LLM extraction against the blinded reference standard on the held-out test set (200 records), with keyword baseline and inter-rater reliability.

| **Item** | **Model / rater** | **Sensitivity (95% CI)** | **Specificity (95% CI)** | **Accuracy** | **κ** |
|---|---|---|---|---|---|
| BP fall | gpt-oss:20b | 100% (86–100) | 88% (82–92) | 90% | 0.64 |
|  | gemma3:27b | 100% (86–100) | 95% (91–98) | 96% | 0.83 |
|  | Both-model flag | 100% (86–100) | 97% (93–98) | 97% | 0.87 |
| Symptoms | gpt-oss:20b | 87% (71–95) | 94% (89–97) | 93% | 0.75 |
|  | gemma3:27b | 97% (84–99) | 93% (88–96) | 94% | 0.78 |
|  | Both-model flag | 87% (71–95) | 95% (91–98) | 94% | 0.78 |
| Interventions | gpt-oss:20b | 96% (88–99) | 94% (89–97) | 94% | 0.87 |
|  | gemma3:27b | 95% (85–98) | 93% (88–96) | 94% | 0.84 |
|  | Both-model flag | 91% (80–96) | 96% (91–98) | 94% | 0.86 |
| Keyword baseline (no LLM, n=200) | BP fall / symptoms / interventions | 100 / 65 / 93% | 75 / 59 / 77% | 78 / 60 / 81% | 0.42 / 0.13 / 0.59 |
| Inter-rater (2 physicians, held-out test set, n=200) | BP fall / symptoms / interventions | — | — | 98.0–99.5% | 0.98 / 0.94 / 0.95 |

Reference standard: physician scoring under a written, versioned codebook, blinded to model output. The 200 records were drawn at random from candidate records that had not been used for prompt or codebook development; documented BP falls were present in 24, symptoms in 31 and interventions in 55. Metrics are for the stored output of the full run. Both-model flag: positive when both models are positive, evaluated in all 200 records; the both-model flags for symptoms and interventions enter definitions C and D, and the documented BP fall is not part of definitions A to D. Keyword baseline: the candidate-selection keyword groups applied directly as per-item classifiers to the same 200 records (no LLM). Inter-rater reliability was measured on the same 200 records (second physician, blinded to the first rater and to the model output). CI, confidence interval; κ, Cohen’s kappa.

The 122 sampled inter-model disagreements fell into interpretable categories (Supplementary Table S2). Numeric-only BP mentions, that is values written without any statement of a fall, accounted for 60 of 122. Other categories included symptom vocabulary differences (10), uncertainty about whether a documented instruction was carried out (10), negated symptoms (9), the wording of continued ultrafiltration pauses (9), and events outside the session (12). In each category, the codebook contains an explicit rule, so the correct judgement could be determined; the disagreements arose because one of the two models did not follow the corresponding instruction in the prompt.

Two further checks looked for events that the keyword net had missed. In the machine-log cross-check, both models judged a symptom or an intervention to be documented in 58 of the 542 sessions. The first rater reviewed these 58 sessions and found one documented event that the keyword net had missed. In the other 57, the documented item was unrelated to hypotension during the session (for example, a prescription adjustment or a toilet break). In the 300 sessions outside the keyword net that were read in full, a documented symptom or intervention was found in three (1.0%; 95% confidence interval 0.3–2.9); the wording was not covered by the net.

The review also included the 30 definition-D-positive sessions, which the first rater could not distinguish from the others. The first rater found a documented symptom or intervention in 25 of the 30. Of the other five, three had a symptom recorded after the end of the session or at home, and two had no documented symptom or intervention for hypotension.

### Frequency of IDH according to each definition

In the 107,974 sessions of the primary analysis set, definition A (nadir) was met in 5.5%, definition B (fall) in 40.0%, definition C (intervention) in 8.2% and definition D (symptomatic IDH) in 7.1%; D-union was met in 7.8%. The symptom criterion (S) was met in 5,106 sessions (4.7%). Table 3 shows the frequencies by modality.

**Table 3.** Frequency of IDH according to each definition, overall and by modality.

|  | **Sessions** | **A<br>nadir** | **B<br>fall** | **C<br>intervention** | **S<br>symptom criterion** | **D<br>symptomatic IDH** | **D-union** | **D-objective** |
|---|---|---|---|---|---|---|---|---|
| Overall | 107,974 | 5.5% | 40.0% | 8.2% | 4.7% | 7.1% | 7.8% | 3.3% |
| HD | 29,986 | 5.2% | 33.2% | 8.3% | 4.1% | 6.6% | 7.2% | 2.1% |
| I-HDF | 74,951 | 5.4% | 42.6% | 8.2% | 5.0% | 7.4% | 8.2% | 3.9% |
| OL-HDF | 3,037 | 10.6% | 40.3% | 6.3% | 3.6% | 5.5% | 6.3% | 1.8% |

A: nadir SBP <90 mmHg. B: SBP fall ≥30 mmHg from the first intradialytic measurement. C: documented acute intervention (both models positive), machine-recorded rapid fluid bolus, or ultrafiltration interruption ≥15 min. S: symptom criterion, that is hypotension-related symptoms documented in the nursing record (both models positive). S has no BP requirement and is therefore not an IDH definition. D: (A or B) and (S or C). D-union: as D, with documented symptoms and interventions counted when either model is positive. D-objective: (A or B) and a machine-recorded intervention, with no nursing-record input. The stricter form of definition D, (A or B) and S and C, was met in 3,027 sessions (2.8%). HD, haemodialysis; I-HDF, intermittent infusion haemodiafiltration; OL-HDF, online haemodiafiltration; SBP, systolic blood pressure.

Definition D was met through different combinations of its criteria. Of the 7,661 sessions that met definition D, definition A alone was met in 543 (7%), definitions A and B together in 2,977 (39%), and definition B alone in 4,141 (54%). For the clinical criterion, both a documented symptom and an intervention were present in 3,027 sessions (40%), a symptom only in 814 (11%), and an intervention only in 3,820 (50%). The stricter form that requires both was therefore met in 2.8% of the 107,974 sessions. The intervention was identifiable only from the nursing text in 47.4% of the 8,848 sessions that met definition C. Accordingly, D-objective, which uses no nursing-record input, was met in only 3.3% of the 107,974 sessions, less than half the frequency of definition D (7.1%). A documented BP fall was present in the nursing records of 5,456 sessions (5.1%). Of these 5,456 sessions, definition A or B was met on the measured BP in 86%, and a documented symptom or an intervention was present in 92%.

### Patient-level distribution

Definition D was met at least once in 212 of the 225 patients (94.2%) who had at least 20 sessions. The median per-patient event rate was 5.3% (75th percentile 12.1%, 90th percentile 19.9%, maximum 65.2%). Events were concentrated: the most affected tenth of patients accounted for 38.6% of all events.

### Agreement between definitions

Agreement between the definitions ranged from slight to strong (Table 4). Definition B (fall) agreed poorly with definition A (nadir; kappa = 0.09) and with definition C (intervention; kappa = 0.12). Definition A agreed moderately with definition C (kappa = 0.41). Definition D without its intervention criterion, that is (A or B) and S, agreed with definition C at kappa = 0.45. The full definition D agreed strongly with definition C (kappa = 0.82); C is part of D, so this value is partly built in, and Figure 3 shows the two non-overlapping regions. Definitions A and B are also parts of D, so their agreement with D is partly built in. Even so, definition A agreed with definition D more strongly (kappa = 0.48) than definition B did (kappa = 0.18).

**Figure 3.**
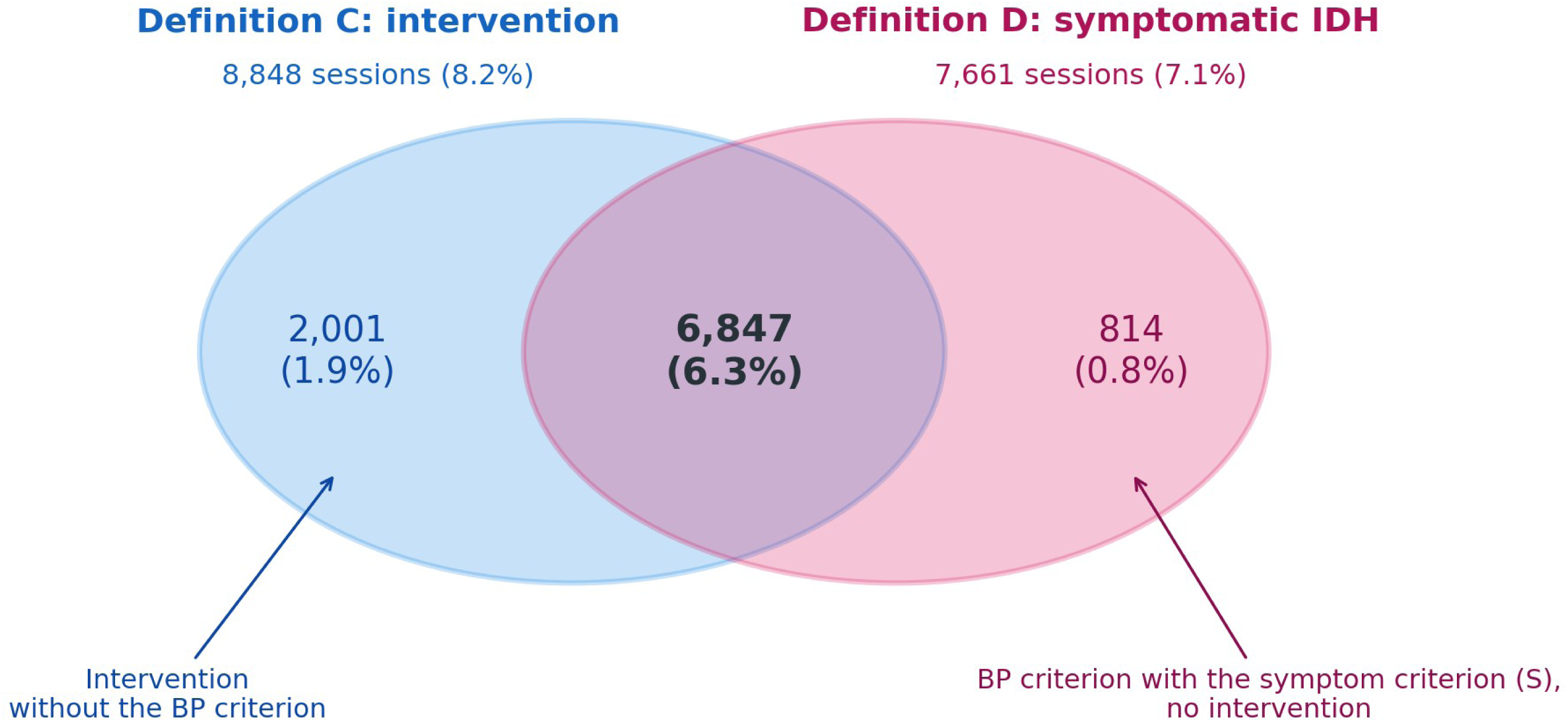
Overlap between definition C (intervention) and definition D (symptomatic IDH) in 107,974 sessions. C selects 8,848 sessions (8.2%) and D selects 7,661 sessions (7.1%); 6,847 sessions (6.3%) meet both (κ = 0.82). An intervention was recorded without the BP criterion in 2,001 sessions; these sessions meet C but not D, because D also requires the BP criterion. The BP criterion and the symptom criterion (S) were met without an intervention in 814 sessions; these sessions meet D but not C. BP, blood pressure; IDH, intradialytic hypotension.

**Table 4.** Pairwise agreement between IDH definitions (Cohen’s κ, 107,974 sessions). Definitions A to D and the symptom criterion (S) are given in **Table 3**.

| **Pair** | **κ** | **Interpretation** |
|---|---|---|
| A × B | 0.09 | Definition B (fall) is met in 40% of sessions and agrees poorly with definition A (nadir) |
| B × C | 0.12 | Definition B agrees poorly with definition C (intervention) |
| A × C | 0.41 | Definition A agrees moderately with definition C |
| ((A or B) and S) × C | 0.45 | Definition D without its intervention criterion |
| A × D | 0.48 | (A is part of D) Definition A is closer to definition D than definition B is |
| B × D | 0.18 | (B is part of D) Most sessions that meet definition B have no documented symptom and no intervention |
| C × D | 0.82 | Strong agreement, partly by construction (C is part of D); see Figure 3 |

### Documented symptoms underlying definition D

Among the 5,106 sessions that met the symptom criterion (S), the most frequent categories were general malaise (61.1%), nausea or vomiting (17.6%), cold sweat (11.2%) and yawning (11.1%), followed by dizziness, reduced consciousness and muscle cramps (Table 5). Nausea, vomiting, yawning, dizziness and muscle cramps are among the symptoms listed in the K/DOQI definition [4].

**Table 5.** Documented symptom categories among the 5,106 sessions that met the symptom criterion (S). Categories are not mutually exclusive.

| **Category** | **Sessions** | **% of symptom-positive sessions** |
|---|---|---|
| General malaise / feeling unwell | 3,120 | 61.1 |
| Nausea or vomiting | 899 | 17.6 |
| Cold sweat / diaphoresis | 574 | 11.2 |
| Yawning | 566 | 11.1 |
| Dizziness or light-headedness | 458 | 9.0 |
| Reduced consciousness or responsiveness | 406 | 8.0 |
| Muscle cramps | 400 | 7.8 |
| Fatigue or weakness | 274 | 5.4 |
| Chest symptoms or palpitations | 223 | 4.4 |
| Abdominal or epigastric discomfort | 216 | 4.2 |
| Facial pallor | 130 | 2.5 |
| Headache | 111 | 2.2 |

Phrases extracted by either model, grouped into clinical categories; remaining uncategorized phrases were individually rare (≤19 sessions each).

### Robustness

The frequency of definition D changed little in every sensitivity analysis. It stayed between 6.3% and 7.9% when the thresholds were varied (nadir 80–100 mmHg, fall 20–40 mmHg, interruption 5–30 minutes; Supplementary Table S3). When a documented BP fall was accepted as an alternative to the measured BP criterion, the frequency of definition D was 7.7%. The full reading outside the keyword net found missed events in 1.0% of sessions. Applied to all 29,217 sessions of this kind, this corresponds to about 290 additional sessions and would raise the frequency of definition D from 7.1% to about 7.4%. The frequency of definition D also stayed at 7.0–7.1% when we excluded the nine patients identified at screening, and when we corrected the adjudicated BP values. Counting continued ultrafiltration pauses as interventions affected at most 9 sessions (0.01%), so this codebook decision does not change the reported frequencies.

Definition A, which uses BP values alone, was less stable. Its frequency fell from 5.5% to 4.6% when the nine patients identified at screening were excluded. Five patients with chronically low BP account for about three quarters of this shift. These five patients had 2,237 sessions. Definition A was met in 867 of them (38.8%), and definition D in only 139 (6.2%).

### Exploratory landmark survival analysis

Of the 225 eligible patients, 7 died before the landmark. Of the remaining 218 patients, 203 had follow-up after the landmark and entered the analysis (73 deaths during 636 person-years of follow-up; median follow-up 2.8 years; Supplementary Figure S1). Among these 203 patients, diabetes was present in 53.2% and cardiovascular disease in 42.4% (Supplementary Table S4).

Figure 4a shows all-cause mortality by the IDH rate under definition D (symptomatic IDH) in the first 180 days. In patients with a rate of 15% or higher (n = 30), mortality was 26.1 per 100 person-years, versus 9.1 and 10.5 per 100 person-years in the two lower groups (log-rank p < 0.001).

**Figure 4.**
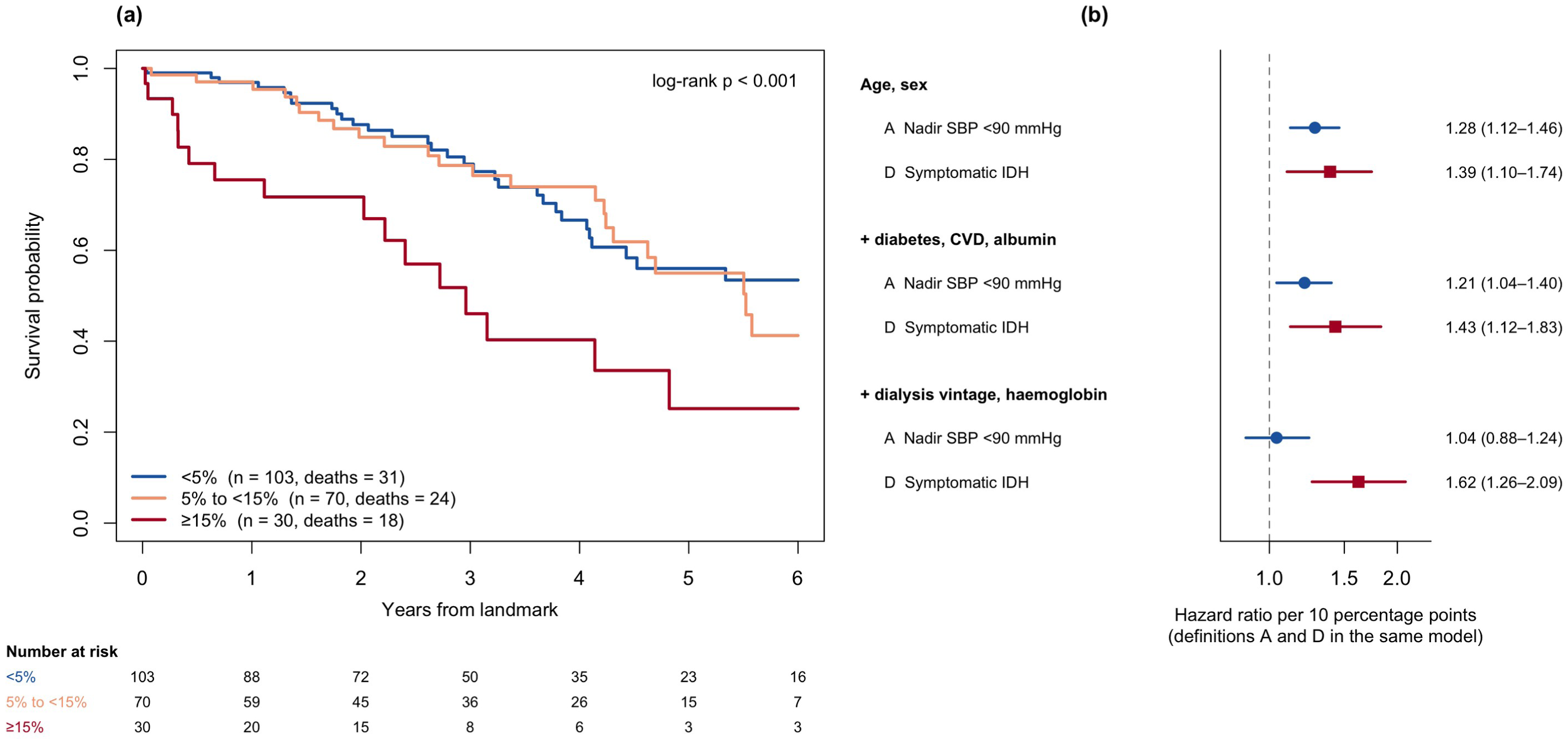
Exploratory landmark survival analysis (203 patients; 73 deaths). Follow-up begins 180 days after the first observed session (landmark). (a) All-cause mortality by the IDH rate under definition D (symptomatic IDH) in the first 180 days. (b) Hazard ratios per 10 percentage points of IDH rate for definitions A and D entered in the same model, with three sets of covariates and 95% confidence intervals. The three groups in panel (a) are for display only; the analysis used the IDH rate as a continuous variable (panel b). CVD, cardiovascular disease; IDH, intradialytic hypotension; SBP, systolic blood pressure.

Per 10 percentage points of IDH rate, the age- and sex-adjusted hazard ratios were 1.34 (95% CI 1.20– 1.51) for definition A, 1.10 (1.01–1.21) for B, 1.42 (1.19–1.71) for C and 1.58 (1.28–1.96) for D. Additional covariate adjustment (diabetes, cardiovascular disease and albumin; then dialysis vintage and haemoglobin) left the hazard ratios for C and D almost unchanged (C, 1.45 and 1.51; D, 1.61 and 1.67), whereas the hazard ratio for A decreased (1.29 and 1.17). The association of B was the weakest in every analysis (hazard ratio 1.00 to 1.14). Supplementary Table S5 shows all estimates. For the stricter form that requires both a documented symptom and an intervention, the hazard ratios were of similar size, but the confidence intervals were wider (1.50 [0.94–2.38]; with additional covariates, 1.77 [1.12–2.81] and 1.67 [1.03–2.73]), because the rate of this form varied little between patients (median 1.3%, interquartile range 0.0–2.7%).

Finally, we modelled definitions A and D together (Figure 4b). With adjustment for age and sex, both remained associated with mortality (A, 1.28 [1.12–1.46]; D, 1.39 [1.10–1.74]). With additional covariates, the hazard ratio for D, adjusted for A, was 1.43 (1.12–1.83) and then 1.62 (1.26–2.09), whereas the hazard ratio for A, adjusted for D, decreased to 1.21 (1.04–1.40) and then to 1.04 (0.88–1.24).

## DISCUSSION

This study has three main findings. First, a fully on-premise pipeline of two open-weight LLMs structured 43,843 real-world nursing records with high specificity and good sensitivity. Second, the four IDH definitions identified substantially different sets of sessions when they were applied to the same 107,974 sessions. Third, definition D (symptomatic IDH) was stable when the thresholds were varied, when the adjudicated BP values were corrected and when the nine patients identified at screening were excluded. The frequency of definition A (nadir), in contrast, depended on a few patients with chronically low BP.

Earlier work showed that free text holds symptom information, but it did not validate a complete on-premise pipeline on real-world records. Classical natural-language processing has shown that free text captures symptoms better than administrative coding in haemodialysis [9], but it needs task-specific engineering. LLM extraction has been tested on public corpora [10], in a small single-centre study with a sensitivity of 71% [11], in a large cloud-based pipeline [12] and, as a pilot, in an on-premise open-source pipeline [20]. The present study adds three things. It uses real-world records and runs on a single desktop computer, with no data leaving the facility. It measures accuracy in the same way as for a diagnostic test. The test records had not been used for development. The reference standard was set blind to the model output, and inter-rater reliability was measured. It also looks for missed events, with the machine logs and with a full reading of sessions outside the keyword net. Keyword matching alone was not sufficient. On the same 200 records, kappa with keyword matching was 0.13 for symptoms and 0.59 for interventions; with the both-model flags, it was 0.78 and 0.86. The LLM step was therefore necessary, and its accuracy has been measured.

Three points about the models should be stated plainly. First, the models did not reach human performance. Kappa between the both-model flags and the reference standard was 0.78–0.87, and kappa between the two physicians was 0.94–0.98. Second, two models were needed. For documented BP falls, requiring both models to be positive reduced the false positives from 21 to 6. Third, the remaining weaknesses can be reduced as models improve. The codebook, the reference standard and the held-out test set do not depend on the models, so any future model or prompt can be tested against them in the same way. The IDH definitions are applied after extraction. The pipeline can therefore be updated without changing the definitions of IDH.

The four definitions identified largely different sessions, and this may explain why their associations with mortality differ. Flythe and colleagues showed that the association between IDH and mortality depends on the definition [8]. Two widely used definitions, A (nadir) [8, 18] and B (fall) [7, 8, 19], agreed only slightly better than chance (kappa = 0.09). The disagreement is expected. A fall of 30 mmHg from a typical starting SBP of 156 mmHg leaves the patient normotensive, and a chronically hypotensive patient can cross 90 mmHg with almost no fall. Definition B was met in 40% of sessions, consistent with the 43.5% reported in a prospective European cohort [19], and it agreed only slightly with definition C (intervention; kappa = 0.12). Definition B may therefore describe the expected course of BP during dialysis rather than a distinct event. Definition A agreed moderately with definition C (kappa = 0.41) and was closer to definition D than definition B was. Definitions C and D disagreed in two groups of sessions (Figure 3). An intervention was recorded without the BP criterion in 2,001 sessions; these may reflect pre-emptive action, or interventions for reasons other than hypotension. The BP criterion and the symptom criterion were met without an intervention in 814 sessions; these may reflect symptoms that were managed by observation alone. We did not examine the reasons in individual sessions. Thus, definitions that share the name IDH do not describe the same sessions.

Definition D follows the structure of the guideline definitions, but it is not identical to them. The K/DOQI and EBPG definitions combine a fall in SBP of ≥20 mmHg, or in mean arterial pressure of ≥10 mmHg, with symptoms (K/DOQI) or with clinical symptoms and the need for a nursing intervention (EBPG) [4, 5]. Because symptoms and about half of the interventions are documented only as free text, such definitions have been difficult to apply to large datasets [6]. Our pipeline makes this feasible. Definition D is specific to this study and differs in two ways. First, it uses the BP criteria that are common in research: a nadir SBP <90 mmHg or a fall of ≥30 mmHg [1, 6, 8, 18, 19, 21]. Second, the clinical criterion is met by symptoms or by an intervention, whereas the EBPG definition includes both. We did not require both because symptoms are incompletely documented in routine records. A prospective study recorded symptoms actively at every session [19]. In that study, a clinical event was present in 256 of the 300 sessions (85%) that had a fall in BP and a nursing intervention. In our routine records, symptoms were documented in 3,027 of the 6,847 sessions (44%) that met the BP criterion and definition C. When both a symptom and an intervention were required, the frequency fell from 7.1% to 2.8%, but the hazard ratios for mortality were of similar size.

The clinical picture of definition D is consistent with established knowledge of IDH. The K/DOQI definition lists symptoms that include abdominal discomfort, yawning, nausea, vomiting, muscle cramps and dizziness or fainting [4]. Our codebook covers these symptoms and adds malaise, cold sweat and pallor. Sessions that met definition D were concentrated in a minority of patients, as reported before [19, 21]. Five patients with chronically low BP show a weakness of definition A: definition A was met in 38.8% of their sessions, but definition D in only 6.2%. Definition D therefore does not need a manual exclusion of such patients. Taken together, these properties suggest that definition D describes clinically meaningful IDH better than definitions A and B.

The exploratory survival analysis is consistent with this advantage of definition D. Definition B showed only a weak association with mortality. Definitions A, C and D were associated with mortality, and the hazard ratio was highest for definition D. When definitions A and D were modelled together with clinical covariates, the association of D persisted and that of A did not. However, the patients’ IDH rates under definitions A and D were correlated (Spearman’s rank correlation coefficient 0.68) and the number of deaths was modest, so their separate contributions cannot be estimated reliably. In the earlier cohort study, definitions that included symptoms or interventions were not associated with mortality after adjustment [8]. That analysis differed from ours in two ways. Symptom and intervention data came from the monthly monitored sessions of a clinical trial, and patients were classified by whether a definition was met in at least 30% of sessions. We used every session in the first 180 days and treated the rate as a continuous exposure. These differences, or others, may explain why the two studies found different results. The confirmatory prognostic analysis is the subject of a subsequent study.

This study has several strengths. It was carried out in a free-standing dialysis clinic, by a practising nephrologist, on a single consumer desktop computer released in 2022, with openly available models. It used every session over eight years, not a sample, and linked the nursing text to machine-recorded interventions and measured BP in the same session. The prompt and the codebook are published in full, so the work can be repeated elsewhere.

This study has limitations. First, it is a single-centre study of Japanese nursing records. Vocabulary and documentation culture differ across facilities, so the transferability of the prompt and the codebook must be confirmed elsewhere. Second, the symptom and intervention criteria depend on what the nurses documented, so the frequency of definition D (7.1%) may be an underestimate. The keyword net also missed some documented events; correcting for these would raise the frequency to about 7.4%. The frequency may also be overestimated in some sessions. The models read each record separately. They cannot tell whether a symptom occurred during the session, after it had ended, or at home. In the review of 30 definition-D-positive sessions, three were counted only because of symptoms after the session or at home. Finally, some responses to hypotension were not counted, for example lowering the dialysate temperature, because neither the codebook nor the machine variables covered them. Third, the survival analysis is exploratory. The number of deaths was modest for the number of covariates, and the IDH rate was measured only in the first 180 days. Fourth, one physician, who also led the development of the prompt and the codebook, created the reference standard. A second physician scored the same 200 records independently and agreement was high, but both raters work at the same facility. The test set of 200 records was too small to compare accuracy between patient subgroups or between years. Fifth, the accuracy reported here was obtained with two specific models and one prompt. A different model or prompt must be validated again against the same reference standard.

In conclusion, locally deployed open-weight LLMs can turn dialysis nursing records into validated, analysis-ready variables on a single desktop computer, with no patient data leaving the premises. The four IDH definitions selected substantially different sessions. A symptomatic IDH definition that follows the structure of the guideline definitions was stable and consistent with clinical practice in this cohort, and the pipeline makes such definitions measurable at scale. If the approach is confirmed at other facilities, outcome studies and multi-centre efforts to standardize the definition of IDH could apply symptomatic definitions to routine data.

## Supporting information

TRIPOD-LLM checklist

## STATEMENTS

### Ethics approval

The study protocol was approved by the Research Ethics Committee of the Faculty of Medicine, University of Miyazaki (approval number O-2044), acting as the single ethics committee for this multi-institutional collaborative study. The study was conducted in accordance with the Declaration of Helsinki and the Japanese Ethical Guidelines for Medical and Biological Research Involving Human Subjects. The requirement for individual informed consent was waived because of the retrospective design; an opt-out notice was made available to patients.

### Data availability statement

The research database contains routinely collected clinical data and free-text nursing records, which cannot be shared publicly for privacy reasons. The full extraction prompt, the scoring codebook (English translations; Japanese originals available from the corresponding author), the disagreement taxonomy and summary validation data are provided as supplementary material. Analysis scripts are available from the corresponding author on reasonable request.

### Authors’ contributions

K.I. conceived the study, constructed the database, developed and ran the LLM pipeline, created the reference standard, performed the analyses and wrote the manuscript. S.F. supervised the study design and interpretation and critically revised the manuscript. Both authors approved the final version.

## Acknowledgements

We thank the nursing staff of the facility, whose records are the substance of this study, and M.I., who served as the second rater for the reliability studies.

## Use of artificial intelligence

The locally hosted LLMs described in the Methods were the object of this study and were used only for the extraction tasks reported. In addition, a general-purpose AI assistant was used to draft analysis code and to help edit the English text. The authors reviewed and ran all code, verified all analyses and data interpretations, and approved the final text; they take full responsibility for the content.

## SUPPLEMENTARY MATERIAL (list)

Supplementary Text S1. LLM extraction prompt (English translation), including the 10 candidate-selection keywords.

Supplementary Text S2. Scoring codebook, version 2.1 (English translation).

Supplementary Text S3. Intra-rater re-scoring during codebook development.

Supplementary Table S1. Record sets used for development and validation.

Supplementary Table S2. Sources of the 122 inter-model disagreements.

Supplementary Table S3. Frequency of IDH according to each definition when the thresholds are varied.

Supplementary Table S4. Characteristics of the patients in the exploratory survival analysis.

Supplementary Table S5. Exploratory survival analysis: hazard ratios across adjustment sets.

Supplementary Figure S1. Selection of sessions and patients.

TRIPOD-LLM checklist.

