## Supplementary material for "Defining intradialytic hypotension: a comparison of four definitions across 107,974 sessions, enabled by on-premise language-model structuring of nursing records": TRIPOD-LLM checklist

Research design: LLM evaluation (existing open-weight models used without training or fine-tuning). LLM task: classification (three items per nursing record). Items that apply only to other designs or tasks are marked as not applicable. Item descriptions are abbreviated; the full wording is given in the TRIPOD-LLM statement (reference 13 of the manuscript). Locations refer to the sections of the manuscript.

| Section | Item | Topic | Applicable | Reported in |
|---|---|---|---|---|
| **Title** | 1 | Study identified as an LLM evaluation; task, target population and outcome | Yes | Title; Abstract (Background and Methods) |
| **Abstract** | 2 | TRIPOD-LLM for Abstracts | Yes | Abstract |
| **Introduction** | 3a | Healthcare context, rationale and existing approaches | Yes | Introduction, paragraphs 1–3 |
| | 3b | Target population, intended use and intended users | Yes | Introduction, paragraphs 2–3; Discussion, strengths and conclusion |
| | 4 | Objectives, including the stage of development or validation | Yes | Introduction, last paragraph |
| **Methods: data** | 5a | Sources of data for development and evaluation | Yes | Methods, Data sources and database construction; Methods, LLM-based structuring of nursing records; Supplementary Table S1 |
| | 5b | Data points and their distribution (setting, language, number of positive records) | Yes | Methods, Study design and setting; Table 1; Table 2 footnote; Discussion, limitations (Japanese nursing records) |
| | 5c | Dates of the oldest and newest text | Yes | Methods, Study design and setting (July 2018 to October 2026; all record sets were drawn from this corpus) |
| | 5d | Pre-processing and quality checks | Yes | Methods, LLM-based structuring of nursing records (keyword net); Methods, Blood pressure quality control; Supplementary Text S1 |
| | 5e | Handling of missing and imbalanced data | Yes | Methods, Blood pressure quality control (erroneous readings set to missing); Methods, Data sources (exclusions); Methods, Reference standard, validation and reliability (checks for events outside the keyword net) |
| **Methods: analytical** | 6a | LLM name, version and last date of training data | Yes | Methods, LLM-based structuring of nursing records (model names, parameter counts, quantization, runtime version; references 16 and 17). Training-data cut-off dates are not reported in the manuscript; see the developers’ documentation [16, 17]. |
| | 6b | LLM development process | Not applicable (LLM development or fine-tuning only) | — |
| | 6c | Text generation, prompting and inference settings | Yes | Methods, LLM-based structuring of nursing records (temperature 0, JSON-constrained output, reasoning effort); Supplementary Text S1 (full prompt) |
| | 6d | Raw and post-processed outputs | Yes | Methods, LLM-based structuring of nursing records (three items per record, separate field for negated symptoms, both-model flags) |

| Section | Item | Topic | Applicable | Reported in |
| --- | --- | --- | --- | --- |
| | 6e | Classification details and thresholds | Yes | Methods, LLM-based structuring of nursing records (positive when both models are positive; no probability thresholds); Methods, Definitions of intradialytic hypotension |
| **Methods: LLM output** | 7a | Quality metrics for generated text | Not applicable (other LLM tasks) | — |
| | 7b | Relevance of the metrics and relation to human evaluation | Yes | Methods, Reference standard, validation and reliability; Methods, Statistical analysis; Results (comparison with inter-rater agreement) |
| | 7c | Outcome definition, how predictions were generated, and date of inference | Yes | Methods, LLM-based structuring of nursing records; Methods, Definitions of intradialytic hypotension. The date of inference is not reported; the models were run locally with fixed weights and a stated runtime version. |
| | 7d | Assessors: qualifications, instructions and agreement | Yes | Methods, Reference standard, validation and reliability; Supplementary Text S2; Table 2 |
| | 7e | Comparison with other LLMs, humans and baselines | Yes | Table 2 (two models, keyword baseline, inter-rater reliability); Results, LLM structuring and validation |
| **Methods: annotation** | 8a | Annotation procedure and guidelines | Yes | Methods, Reference standard, validation and reliability; Supplementary Text S2 (codebook) |
| | 8b | Number of annotators, double annotation and agreement | Yes | Methods, Reference standard, validation and reliability (two raters; all 200 test records scored by both); Table 2 |
| | 8c | Background of the annotators | Yes | Methods, Reference standard, validation and reliability (first rater: nephrologist); Supplementary Table S1 footnote (both raters are physicians at the study facility) |
| **Methods: prompting** | 9a | Prompt design, curation and selection | Yes | Methods, LLM-based structuring of nursing records (two-stage development, one revision, fixed before the full run); Supplementary Text S1 |
| | 9b | Data used to develop the prompts | Yes | Methods, LLM-based structuring of nursing records; Supplementary Table S1 (sets 1 and 2; no overlap with the held-out test set) |
| **Methods: summarization** | 10 | Pre-processing before summarization | Not applicable (other LLM tasks) | — |
| **Methods: instruction tuning** | 11 | Instruction tuning or alignment | Not applicable (LLM development or fine-tuning only) | — |
| **Methods: compute** | 12 | Compute resources | Yes | Methods, Study design and setting (hardware); Methods, LLM-based structuring of nursing records (about one week of unattended batches) |
| **Ethical approval** | 13 | Ethics committee approval and consent | Yes | Statements, Ethics approval |
| **Open science** | 14a | Funding and role of the funder | Yes | Statements, Funding |
| | 14b | Conflicts of interest | Yes | Statements, Conflict of interest statement |
| | 14c | Availability of the study protocol | Not applicable (evaluation in healthcare settings only) | — |
| | 14d | Study registration | Not applicable (evaluation in healthcare settings only) | — |

| Section | Item | Topic | Applicable | Reported in |
| --- | --- | --- | --- | --- |
| | 14e | Data availability | Yes | Statements, Data availability statement |
| | 14f | Code availability | Yes | Statements, Data availability statement; Supplementary Texts S1 and S2 |
| **Public involvement** | 15 | Patient and public involvement | Not applicable (evaluation in healthcare settings only) | — |
| **Results: participants** | 16a | Flow of patients and text data | Yes | Figure 1; Supplementary Figure S1; Supplementary Table S1 |
| | 16b | Characteristics of the data sets | Yes | Table 1; Table 2 footnote; Supplementary Table S4 |
| | 16c | Comparison of development and evaluation data | Yes | Supplementary Table S1 (selection of each record set; no overlap between sets). Distributions of the development and test sets are not compared in the manuscript. |
| | 16d | Numbers of participants and outcome events in each analysis | Yes | Table 2; Table 3; Results, Exploratory landmark survival analysis |
| **Results: performance** | 17 | Performance on the pre-specified metrics | Yes | Results, LLM structuring and validation; Table 2 |
| **Results: LLM updating** | 18 | Results of any model updating | Yes | Methods, LLM-based structuring of nursing records (the models were not updated; the prompt was revised once before the full run and not changed afterwards) |
| **Discussion** | 19a | Overall interpretation, including fairness | Yes | Discussion, paragraphs 1–7; Discussion, limitations (fourth: the test set was too small to compare accuracy between patient subgroups or between years) |
| | 19b | Limitations | Yes | Discussion, limitations |
| | 19c | Data challenges (representativeness, missing data, bias) | Yes | Discussion, limitations (first and second) |
| | 19d | Intended use, inputs, users and human oversight | Yes | Discussion, strengths and conclusion; Methods, LLM-based structuring of nursing records |
| | 19e | Handling of poor-quality or unavailable input | Yes | Methods, LLM-based structuring of nursing records (no processing errors in 43,843 records); Results (events outside the keyword net); Discussion, limitations (second) |
| | 19f | User interaction and expertise required | Yes | Discussion, strengths; Methods, Study design and setting |
| | 19g | Next steps for applicability and generalizability | Yes | Discussion, limitations (first and fifth) and conclusion |
