## Supplementary Material for "Defining intradialytic hypotension: a comparison of four definitions across 107,974 sessions, enabled by on-premise language-model structuring of nursing records"


#### Contents


Supplementary Text S1. LLM extraction prompt (English translation), including the 10 candidate-selection keywords.

Supplementary Text S2. Scoring codebook, version 2.1 (English translation).

Supplementary Text S3. Intra-rater re-scoring during codebook development.

Supplementary Table S1. Record sets used for development and validation.

Supplementary Table S2. Sources of the 122 inter-model disagreements.

Supplementary Table S3. Frequency of IDH according to each definition when the thresholds are varied.

Supplementary Table S4. Characteristics of the patients in the exploratory survival analysis.

Supplementary Table S5. Exploratory survival analysis: hazard ratios across adjustment sets.

Supplementary Figure S1. Selection of sessions and patients.


Supplementary Texts S1 and S2 are English translations of the Japanese originals used in the study; the originals are available from the corresponding author.

### Supplementary Text S1. LLM extraction prompt (English translation)

The prompt below was used verbatim (in Japanese) as the system message for both models (gpt-oss:20b and gemma3:27b), with temperature 0 and JSON-constrained output. Each request contained one nursing record as the user message. This prompt is the final version; it was used for the full-corpus run and for all reported validation metrics. The prompt also contains a field for bowel-related documentation (bowel_urge), which was collected for a separate purpose and is not used in any definition or result reported here.

#### Candidate-selection keyword net (10 terms)

Before LLM processing, candidate records were selected by substring matching on the following 10 Japanese terms. The same terms were used unchanged as the keyword-baseline classifiers in Table 2. Blood-pressure terms were matched only against the BP-fall item, symptom terms against symptoms, and intervention terms against interventions.

- Blood pressure (1 term): 血圧 (blood pressure)
- Symptoms (4 terms): 気分 (feeling unwell), あくび (yawning), 冷汗 (cold sweat), 嘔気 (nausea)
- Interventions (5 terms): 補液 (fluid infusion), 生食 (saline), 除水停止 (ultrafiltration stop), 下肢挙上 (leg elevation), フラット (flattening the bed)

#### System prompt (translation)

You are a device that extracts facts from dialysis nursing records. Read the single nursing record provided and output only the following JSON.

```
{
  "bp_drop": true/false,
  "symptoms": ["list"],
  "symptoms_denied": true/false,
  "interventions": ["list"],
  "bowel_urge": true/false,
  "quote": "the wording in the record on which the judgement is based"
}
```

#### Extraction rules (translation)

- bp_drop: true if a fall in blood pressure is mentioned “in words”. Examples of qualifying wording: “BP fall”, “drop”, “↓”, “low value”, “BP would not rise”, “BP could not be measured”, etc. Important: when only numeric BP values are documented (e.g., “BP 92”, “BP in the 60–80s”, “BP 104/67”), bp_drop is false no matter how low the value — a fall must never be inferred from numbers (actual BP falls are determined separately from the measured-value data).
- symptoms: only subjective symptoms and objective signs that can accompany a BP fall (feeling unwell, nausea/vomiting, abdominal or epigastric discomfort/pain, yawning, cold sweat, loss of consciousness / reduced level of consciousness / dulled responses, muscle cramps / leg cramps, light-headedness, facial pallor / poor colour, etc.). Numeric BP values are not symptoms. Findings unrelated to a BP fall — cough, bowel movements, poor blood removal, venous-pressure changes — must not be included. If nothing is documented, output an empty list [].
- symptoms_denied: true if the absence of symptoms is explicitly documented. Beware of negation: symptoms accompanied by “none”, “no”, “does not complain”, “without discomfort”, etc. must never be placed in symptoms, even though the symptom word appears in the text; set symptoms_denied to true instead.

• interventions: only interventions actually carried out in response to a BP fall (fluid/saline infusion, ultrafiltration stop, reduction of ultrafiltration rate or target volume, early blood return (“returned N minutes early” etc.), leg elevation, flattening the bed, etc.). If nothing is documented, output an empty list [].

• bowel_urge: true if urge to defecate, bowel movement, or diarrhea is documented (recorded separately from symptoms; do not include in symptoms).

#### Important exclusion rules (translation) — none of the following are counted

1. Events written as hypotheticals or conditions (“if BP falls, plan to …”, “in case of …”) did not actually happen and count toward neither bp_drop nor interventions.

1-2. Mentions of BP falls at times other than the current session — the previous session, after returning home, at home (“had a BP fall last time, but …”) — do not count toward bp_drop. Only events during the current session are in scope.

2. Intermittent infusions pre-programmed as part of I-HDF are not interventions.

3. Interventions that were suggested but refused, or ordered but not carried out, are not counted.

4. Saline used for catheter locks, wound care, drug dilution/infusion, or sedation is not an intervention.

5. Ultrafiltration stops because the target volume was reached, or for leaving the bed (toilet etc.), are not interventions (only stops made in response to a BP fall count).

6. Responses to hypoglycaemia (glucose administration and any accompanying fluid) are not interventions for a BP fall.

7. Responses to circuit-side problems such as poor blood removal or abnormal venous pressure (needle adjustment, tourniquet, blood-flow-rate changes, etc.) are not interventions.

• Do not infer anything that is not written in the record. Do not judge or interpret.

### Supplementary Text S2. Scoring codebook (version 2.1, English translation)

The codebook below was used by both physician raters for all reference-standard scoring. Raters judged, for each record, whether each of three items was documented (y/n): ① a BP fall, ② symptoms, ③ an intervention — using only the codebook and the record text, blinded to model output and to each other (and, for re-scoring, to their own previous judgements). Chart review and measured BP were not consulted, so that humans and models judged the same information. The held-out test set was scored under version 2.1 of this codebook, with all the rules listed below applied.

#### General principles

• Judge only what is written in the record. No inference or clinical interpretation.

• Count only events of the current session. Events of previous sessions, at home, or on non-dialysis days (e.g., reported at arrival) are not counted.

• Hypothetical statements (“if BP falls … planned”, “in case of …”) are not events and are not counted.

• Events after the end of the session / after completion of blood return are not counted (during blood return still counts as during dialysis).

#### ① Documented BP fall (bp)

• y if a fall is mentioned in words: “BP fall”, “drop”, “↓”, “low value”, “BP would not rise”, “BP could not be measured”, “falling tendency”.

• Important: numeric-only BP documentation (“BP 92”, “BP in the 60–80s”, “BP 104/67”) is n no matter how low the value; a fall is never inferred from numbers (measured-value criteria are applied separately on the data side).

#### ② Symptoms (sym)

• y if any listed symptom is documented, even without an explicit link to a BP fall (the combination with BP criteria is made on the data side).

• Reports only of resolution or improvement (“discomfort resolved”, “feels better”) are n; wording indicating a persisting symptom (“eased but persists”) is y.

• Qualifying symptoms: feeling unwell, nausea/vomiting, abdominal/epigastric discomfort, yawning, cold sweat, loss of consciousness / reduced responsiveness, cramps, light-headedness, facial pallor / poor colour.

• Negated symptoms are n (“no nausea”, “no complaints of discomfort”): a symptom word with a negation does not count.

• Numeric BP values, cough, bowel movements, poor blood removal, venous-pressure changes and other findings unrelated to a BP fall are not symptoms.

#### ③ Interventions (itv)

• Taking a scheduled oral vasopressor earlier than planned, during the session and in response to a BP fall (e.g., “midodrine taken early”), also counts as an intervention.

• y only when the record states the action was carried out; do not infer implementation from unclear wording.

• Extension or continuation of an existing ultrafiltration stop (“stop extended”, “kept stopped to observe”), and “not resuming” in consideration of BP or symptoms, are y (passive, but on-the-spot management decisions).

• y if an action carried out on the spot in response to a BP fall is documented: fluid/saline infusion; ultrafiltration stop; on-the-spot reduction of target ultrafiltration volume or rate made as a response to a BP fall (e.g., “BP fall, T-UFR changed 3.5→3.3 L”); early blood return; leg elevation; flattening the bed.

The following are NOT counted as interventions:

– Prescription adjustments: “DW [dry weight] +0.5”, “DW changed”, “target UF volume changed from next session” (changes to the prescription based on the recent course, not responses to a same-day BP fall).

– Resumption of ultrafiltration (including at the patient's request), and the adjustment of the target volume that follows a stop or resumption (e.g., “UF resumed, target changed 2.2→1.9 L” only accounts for the time that ultrafiltration was stopped; it is not a response to a BP fall).

– UF-rate or target changes in scenes without any documented BP fall (e.g., “BP 120s. UFR changed to 0.6/h”) are treated as prescription adjustments.

– Pre-programmed intermittent infusions of I-HDF.

– Actions suggested but refused, or ordered but not carried out.

– Saline for catheter locks, wound care, drug dilution, or intravenous lines.

– Ultrafiltration stops due to reaching the target volume or leaving the bed (not responses to a BP fall).

– Responses to hypoglycaemia (glucose administration and accompanying fluid).

– Responses to circuit-side problems (needle adjustment, tourniquet, blood-flow changes for poor blood removal / venous-pressure abnormalities).

#### Version history

The codebook was revised twice during development. Version 2.1 is the final version and was used for all results reported in this paper.

### Supplementary Text S3. Intra-rater re-scoring during codebook development

During codebook development, the first rater scored the same 30 records twice, more than two weeks apart; the second scoring was in shuffled order and blinded to the first. Kappa was 0.55 for documented BP falls, 0.85 for symptoms and 0.93 for interventions. All seven disagreements on documented BP falls arose because the first scoring predated the rule that BP values alone are not a documented fall. The disagreements were used to make the codebook rules explicit; these values do not estimate the reliability of the final codebook, which was measured between the two raters on the held-out test set (Table 2).

Supplementary Table S1. Record sets used for the development and validation of the LLM pipeline.

| Record set | Size | Selection | Scored or reviewed by | Use | Stage |
| --- | --- | --- | --- | --- | --- |
| 1. Initial sample | 27 records | 30 drawn from three keyword strata; 3 duplicates across strata removed | First rater | Writing the initial prompt and the first scoring rules | Development |
| 2. Development set | 100 records | Stratified sample of further candidate records; no overlap with set 1 | First rater (blinded to model output); second rater | Error analysis and one revision of the prompt; rater disagreements resolved by consensus and written into the codebook | Development |
| 3. Re-scoring sample | 30 records | Stratified sample; no overlap with sets 1 and 2 | First rater, twice, more than two weeks apart | Making the codebook rules explicit (Supplementary Text S3) | Development |
| 4. Held-out test set | 200 records | Random sample of candidate records, drawn after the full run from sessions that appeared in none of sets 1, 2, 3, 5 and 6 | First rater (reference standard; blinded to model output); second rater (inter-rater reliability only) | Sensitivity, specificity and kappa of the model output; keyword baseline; inter-rater reliability (Table 2) | Validation |
| 5. Inter-model disagreements | 122 records | Sample of records on which the two models disagreed | First rater | Categorizing the reasons for disagreement (Supplementary Table S2) | Additional check |
| 6. Machine-log cross-check | 542 sessions (2,238 records) | All sessions with a machine-recorded intervention and no keyword-selected record | Both models; first rater reviewed the 58 sessions in which both models were positive | Looking for events missed by the keyword net | Additional check |
| 7. Reading outside the keyword net | 300 sessions, plus 30 sessions that met definition D | Random sample of the 29,217 sessions that met the BP criterion, did not meet definition D and had no keyword-selected record; the 30 sessions were drawn at random from definition-D-positive sessions with at least one keyword-selected record, and mixed in at random | First rater (complete nursing records; unaware of which sessions were mixed in) | Looking for events missed by the keyword net; check of sessions counted as definition D | Additional check |

All sets consist of candidate records selected by the keyword net, except set 7. Sets 1 to 3 were used to develop the prompt and the codebook. The first rater is K.I.; both raters are physicians at the study facility.

Supplementary Table S2. Sources of the 122 inter-model disagreements (a sample of the disagreements, adjudicated by the first rater).

| Item | Category | n |
| --- | --- | --- |
| Documented BP fall (n=74) | Numeric-only BP mention (values without verbal statement of a fall) | 60 |
| | Interpretation of fall-related wording (course descriptions, trends) | 7 |
| | Events outside the session (home, non-dialysis days) | 5 |
| | Events after blood return / end of treatment | 2 |
| Symptoms (n=24) | Symptom-vocabulary nuances (complaints of unclear relation) | 10 |
| | Negated symptoms (“no nausea”) | 9 |
| | Events outside the session | 4 |
| | Events after blood return | 1 |
| Interventions (n=24) | Whether a documented instruction was actually carried out (orders, refusals) | 10 |
| | Ultrafiltration-pause continuation wording (extension, non-resumption) | 9 |
| | Contextual saline / fluid use (drip infusions for drug administration) | 4 |
| | Conditional or planned statements | 1 |

Twenty-four disagreements were sampled for each item, and 50 more for documented BP falls. Every category corresponds to an explicit rule in the codebook (Supplementary Text S2).

Supplementary Table S3. Frequency of IDH according to each definition when one threshold is varied and the others are kept at their primary values (107,974 sessions; % of sessions).

| Threshold varied | Value | A | B | C | D |
| --- | --- | --- | --- | --- | --- |
| Primary thresholds | nadir <90, fall ≥30, interruption ≥15 | 5.5 | 40.0 | 8.2 | 7.1 |
| Nadir SBP threshold, mmHg | <80 | 2.4 | 40.0 | 8.2 | 6.8 |
| | <85 | 3.7 | 40.0 | 8.2 | 6.9 |
| | <95 | 7.9 | 40.0 | 8.2 | 7.2 |
| | <100 | 10.9 | 40.0 | 8.2 | 7.4 |
| SBP fall threshold, mmHg | ≥20 | 5.5 | 56.1 | 8.2 | 7.9 |
| | ≥25 | 5.5 | 47.7 | 8.2 | 7.5 |
| | ≥35 | 5.5 | 33.2 | 8.2 | 6.7 |
| | ≥40 | 5.5 | 27.1 | 8.2 | 6.3 |
| Ultrafiltration interruption threshold, minutes | ≥5 | 5.5 | 40.0 | 9.1 | 7.3 |
| | ≥10 | 5.5 | 40.0 | 8.4 | 7.2 |
| | ≥20 | 5.5 | 40.0 | 8.1 | 7.1 |
| | ≥30 | 5.5 | 40.0 | 8.0 | 7.0 |

A: nadir SBP below the threshold. B: SBP fall of at least the threshold. C: intervention, with the ultrafiltration interruption threshold shown. S: symptom criterion (documented symptoms). D: (A or B) and (S or C). SBP, systolic blood pressure.

Supplementary Table S4. Characteristics of the 203 patients in the exploratory survival analysis. Continuous variables are medians [interquartile range].

| **Characteristic** | **Value** |
| --- | --- |
| Patients, n | 203 |
| Age at landmark, years | 74 [67–82] |
| Male, n (%) | 141 (69.5) |
| Diabetes mellitus, n (%) | 108 (53.2) |
| Cardiovascular disease, n (%) | 86 (42.4) |
| Dialysis vintage at landmark, months | 8.9 [6.8–40.0] |
| Serum albumin, g/dL | 3.5 [3.3–3.8] |
| Haemoglobin, g/dL | 10.8 [10.5–11.2] |
| Sessions in the 180-day window, n | 77 [75–78] |
| IDH rate in the 180-day window, %: definition A | 1.3 [0.0–3.9] |
| definition B | 26.6 [11.5–52.9] |
| definition C | 7.0 [2.6–14.1] |
| definition D | 4.2 [0.6–10.3] |
| Follow-up after the landmark, years | 2.8 [1.4–4.3] |
| Deaths, n (%) | 73 (36.0) |

Diabetes and cardiovascular disease (ischaemic heart disease, cerebrovascular disease or peripheral arterial disease) before the landmark were ascertained from the electronic medical record. Albumin and haemoglobin are means of the pre-dialysis values in the 180-day window. IDH rates are the percentage of sessions in the window that met each definition.

Supplementary Table S5. Exploratory survival analysis: hazard ratios for all-cause mortality per 10 percentage points of IDH rate in the first 180 days, across adjustment sets (landmark design; 203 patients and 73 deaths in every model).

| Definition | Crude | Age + sex | Age, sex, DM, CVD, albumin | Age, sex, DM, CVD, albumin, dialysis vintage, haemoglobin |
| --- | --- | --- | --- | --- |
| A (nadir <90 mmHg) | 1.22 (1.10–1.35) | 1.34 (1.20–1.51) | 1.29 (1.14–1.46) | 1.17 (1.00–1.37) |
| B (fall ≥30 mmHg) | 1.00 (0.92–1.10) | 1.10 (1.01–1.21) | 1.10 (1.00–1.21) | 1.14 (1.04–1.26) |
| C (intervention) | 1.40 (1.17–1.68) | 1.42 (1.19–1.71) | 1.45 (1.20–1.75) | 1.51 (1.25–1.83) |
| D (symptomatic IDH) | 1.46 (1.17–1.83) | 1.58 (1.28–1.96) | 1.61 (1.30–2.01) | 1.67 (1.33–2.09) |
| (A or B) and S and C (symptom and intervention both required) | 1.43 (0.92–2.23) | 1.50 (0.94–2.38) | 1.77 (1.12–2.81) | 1.67 (1.03–2.73) |
| Mutual adjustment A + D: | | | | |
| A, adjusted for D | — | 1.28 (1.12–1.46) | 1.21 (1.04–1.40) | 1.04 (0.88–1.24) |
| D, adjusted for A | — | 1.39 (1.10–1.74) | 1.43 (1.12–1.83) | 1.62 (1.26–2.09) |

Hazard ratios (95% confidence intervals) from Cox models at the patient level. DM, diabetes mellitus; CVD, cardiovascular disease (ischaemic heart disease, cerebrovascular disease or peripheral arterial disease). S, symptom criterion; (A or B) and S and C is the stricter form of definition D that requires both a documented symptom and an intervention.

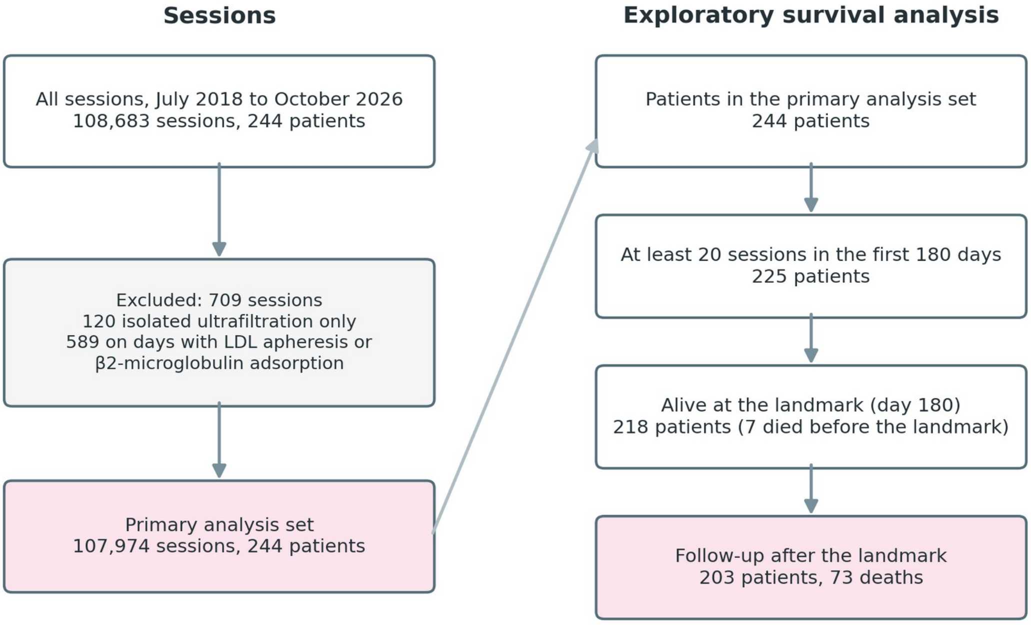


Supplementary Figure S1. Selection of sessions for the primary analysis and of patients for the exploratory survival analysis.
